# Knowledge is Power: Genetic Information and Empowerment Among Autistic Adolescents and Young Adults

**DOI:** 10.64898/2026.12.16.26370571

**Authors:** Samuelle Fajutrao Falk, Ashraf Yahia, Mattias Nordstrand, Yali Zhang, Maria Johansson Soller, Boris Chaumette, Kristiina Tammimies

**Affiliations:** Center of Neurodevelopmental Disorders, Centre for Psychiatry Research, Department of Women’s and Children’s Health, Karolinska Institutet, Stockholm, Sweden; Department of Highly Specialized Pediatric Orthopedics and Medicine, Astrid Lindgren Children’s Hospital, Karolinska University Hospital, Region Stockholm, Stockholm, Sweden; North Stockholm Psychiatry, Region Stockholm, Stockholm, Sweden; Molecular Medicine and Surgery (MMK), Karolinska Institutet, Solna, Sweden; Department of Clinical Genetics and Pathology, Region Skåne, Lund, Sweden; Université Paris Cité, Institute of Psychiatry and Neuroscience of Paris (INSERM U1266), Institut Pasteur (CNRS UMR3571), Paris, France; GHU-Paris Psychiatrie et Neurosciences, Hôpital Sainte Anne, Paris, France; Department of Psychiatry, McGill University, Montreal, QC, Canada

**Keywords:** Autism, genetic counseling, polygenic scores, empowerment, psychiatric genetics

## Abstract

**Background:** Autism is highly heritable, and a growing number of autistic individuals are interested in genetic information about their condition. However, how such information can be best communicated, and whether it benefits them, has rarely been evaluated.

**Methods:** This randomized trial (NCT06740760) evaluated whether communicating genetic information improves empowerment among autistic adolescents and young adults. Participants were randomized to receive genetic information either via a clinician-led session (GI; n = 33) or a self-guided genetic information leaflet (GL; n = 31). Participants with existing genetic data also received their polygenic scores (PGS). The primary outcome was empowerment measured by the modified Genetic Counseling Outcome Scale (mGCOS-24) one week before and one week after the intervention.

**Results:** Empowerment increased significantly in the whole cohort (mean change = 8.22, p < 0.001). Only the GI group demonstrated a statistically significant improvement (mean change = 11.34, p < 0.001); however, there was no significant difference in improvement between the groups (p = 0.081). The largest increase was in the GI group, which received individual genetic results (n = 9; mean change = 14.33, p < 0.001). Neither GL subgroup showed significant change.

**Conclusion:** Providing genetic information may improve empowerment among autistic individuals. Clinician-led sessions were associated with greater improvements than written information alone, although the difference between groups did not reach statistical significance.

## Introduction

Autism is a highly heritable neurodevelopmental condition, affecting 1–3% of the global population (1–3). Both genetic and environmental factors contribute to the etiology of autism; however, genetics play the predominant role, with heritability estimates exceeding 60% (4–6). Autism diagnosis is based on behavioral criteria defined in the Diagnostic and Statistical Manual of Mental Disorders, Fifth Edition (DSM-5) (7), as no biological test is available.

Autism frequently co-occurs with other conditions. Approximately 75% of autistic individuals have at least one additional diagnosis (8), and attention-deficit/hyperactivity disorder (ADHD), anxiety, and depression are among the most common co-occurring conditions (9,10). Although the reasons for this high degree of co-occurrence are not fully understood, evidence from twin, family, and molecular genetic studies suggests that shared genetic factors contribute to overlap across neurodevelopmental and psychiatric conditions (11,12).

Both rare and common genetic variants contribute to the liability of these conditions (8,13–16). For autism, genetic testing is recommended for diagnosing rare genetic syndromes within the condition (17,18). Polygenic scores (PGS) are calculated as the sum of an individual’s risk alleles weighted by their effect sizes estimated in genome-wide association studies (GWAS) (19). In autism, PGS have been shown to be associated with diagnosis and autistic traits (20). Although PGS still capture only a small fraction of total genetic liability, they provide an estimate of an individual’s genetic liability relative to the general population with similar ancestry (21).

Adolescence and the transition to adulthood represent a particularly vulnerable period when the risk of developing mental health difficulties increases (22). Recent studies have shown that autistic individuals and parents of autistic children hope that genetic research will translate into tangible improvements in well-being, and autistic individuals expressed interest in receiving individual genetic findings (23–25). A meta-analysis has estimated that 77% of psychiatric patients and their relatives reported favorable attitudes toward genetic testing (26). These findings highlight both an interest in genetic information within the autism community and a need for approaches that can communicate it in ways that are meaningful, responsible, and responsive to community priorities.

Receiving genetic information may help individuals better understand biological predispositions and promote adaptive behavioral outcomes (27). However, in autism, genetic information is typically communicated to parents or caregivers at the time of diagnosis or genetic testing, if at all (28). Autistic adults have reported that genetic results were not explained to them and have raised concerns about testing without their consent (29). Although PGS are not currently used in routine clinical care for autism, advances in psychiatric genetics suggest that such information may become more relevant in future healthcare settings (30). One promising tool to generally communicate genetic contribution to a condition is the jar model, which illustrates how genetic and environmental factors jointly influence liability to neurodevelopmental and psychiatric conditions (31). The model has been used in psychiatric genetic counseling to support understanding and empowerment among individuals with mental health conditions (32,33). More broadly, genetic information sessions may help individuals make sense of their experiences, reduce feelings of guilt or shame, and challenge stigma regardless of whether individual genetic results are available (34,35).

In this clinical intervention study, we developed a genetic information leaflet with the jar model as starting point, designed specifically for autistic adolescents and young adults. We compared two ways of delivering the same leaflet: either via a clinician-led intervention session or a self-guided leaflet. When available, individualized PGS results were also returned to the participants. We aimed to determine whether this approach could improve understanding of genetic liability, empowerment, and mental well-being.

## Methods

This study was approved by the Swedish Ethical Review Authority (dnr. 2023-06737-01, 2024-04937-02) and conducted in accordance with the Declaration of Helsinki. The study was registered retrospectively with ClinicalTrials.gov during data collection but before analyses (ID NCT06740760, 18/12/2024).

### Recruitment

Participants were recruited between June and October 2024 from two primary sources: a previously established cohort of autistic individuals who had taken part in the “KONTAKT” social skills randomized controlled trial (36), and additional autistic individuals recruited through patient organizations and social media channels. The KONTAKT cohort (n ≈ 450) included individuals aged 15–30 years without intellectual disabilities. All individuals in this cohort were contacted by postal mail and provided with information about the Autism Genomics Sweden (AuGeS) project, along with a link to register interest through the secure research platform BASS4 provided by Karolinska Core Facilities (37). Other participants received the link through interest organization sendouts or via social media.

Individuals who indicated interest in receiving further information were re-contacted by email. A member of the research team followed up with all interested participants by telephone to provide detailed study information, answer questions, and confirm that they had received sufficient information to give informed consent. All participants completed a pre-intervention questionnaire battery, including demographics, through BASS4.

#### Inclusion and Exclusion Criteria

Eligible participants were autistic individuals aged 15–30 years who lived in Sweden, were able to consent independently, understood Swedish-language questions, and were interested in receiving genetic information on autism. Participants unwilling to complete the pre- or post-intervention surveys were excluded.

### Genetic leaflet development

The genetic leaflet covered core concepts in autism genetics relevant to autistic individuals, including an overview of autism and genetics, its heritability, and the current understanding of the genetic basis of autism (Supplementary Table 1). It also described the current knowledge of genetic overlap between autism, ADHD, anxiety, and depression. The original “mental health jar” model was used alongside an adapted version illustrating the genetic architecture of autism. (31). Furthermore, we integrated elements of the Health Belief Model to support discussion of behavioral strategies that may promote improved mental health (27). The final section of the leaflet provided practical recommendations for enhancing mental well-being. For participants who received individualized PGS results, the leaflet included cautionary statements emphasizing that these scores can only explain a small portion of the genetic liability, are not yet well-studied in clinical settings, and currently have no established clinical utility (38). These disclaimers were presented alongside each participant’s individual results to prevent overinterpretation, following recommendations from prior research (39,40) (Supplementary Figure 1). The leaflet was designed using Canva (www.canva.com).

A focus group of autistic individuals (two men and three women), recruited through interest organizations, provided feedback during leaflet development. The group met twice to review draft versions and provide input on clarity, relevance, and tone.

### Intervention

Participants were randomized using block randomization (Randomizer.org) into one of two active intervention arms: a clinician-led genetic information session (registered as genetic counseling), or a leaflet with general genetic information (Figure 1A). All participants answered the modified Genetic Counseling Outcome Scale (mGCOS-24) one week before (pre-intervention) and one week after the respective intervention (post-intervention) (41). This questionnaire was adapted from the original Swedish translation (41) to better suit autism, as in a previous study (42). Additionally, participants answered the Patient Health Questionnaire-9 (PHQ-9) and the Generalized Anxiety Disorder-7 (GAD-7) at the same time points, as well as a post-intervention feedback survey.

**Figure 1.**
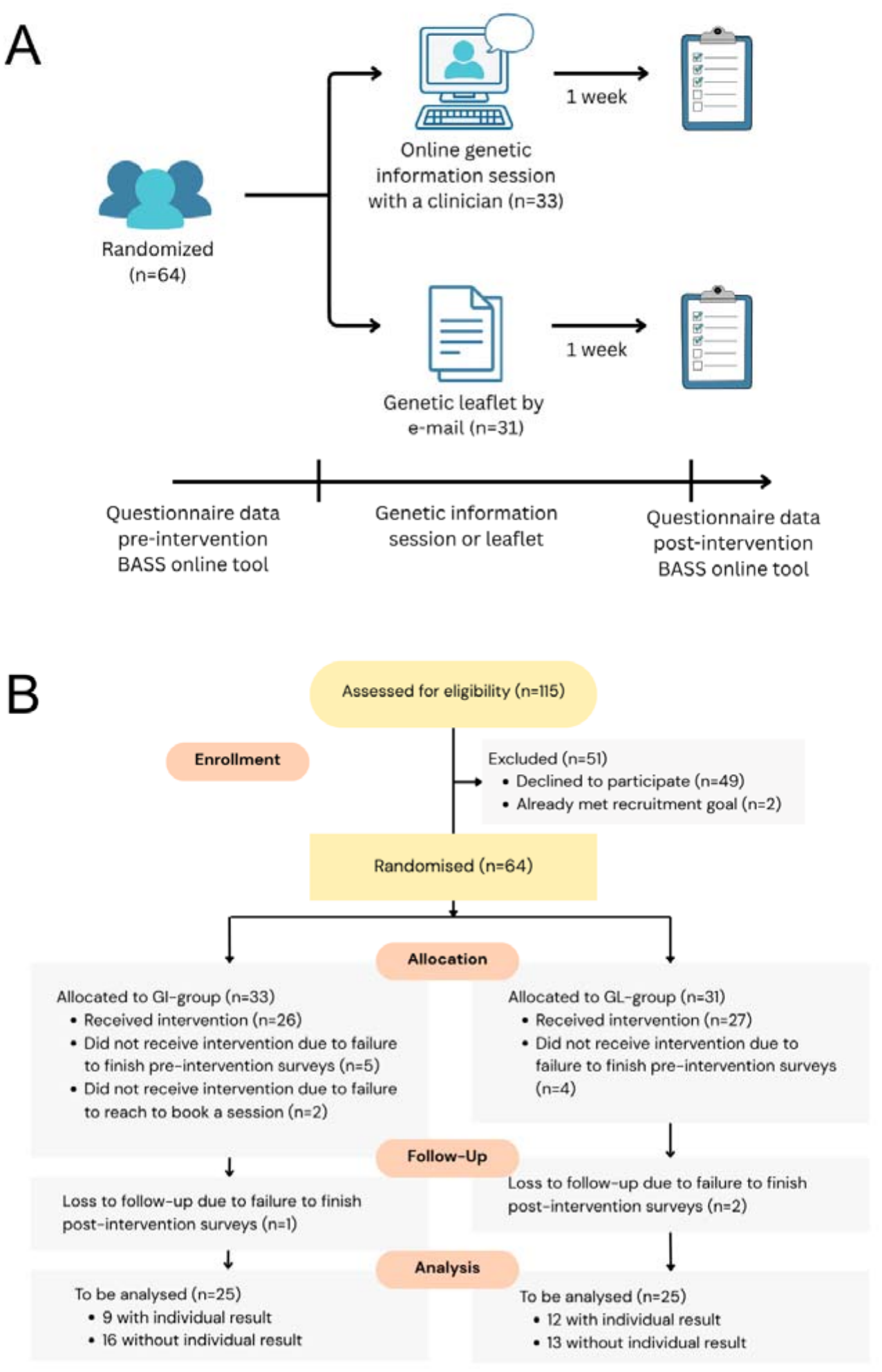
Study design and recruitment of study participants. A) Overall design of the study. B) CONSORT flow diagram showing the recruitment of study participants as well as randomization.

#### Genetic Information Session (GI) Group

Participants randomized to the GI group received a 1-hour clinician-led structured genetic information session, in person or through an online video link, based on the study-specific leaflet. The session included a systematic review of the leaflet, with multiple opportunities for questions and discussion of the material presented. For participants recruited from the previous KONTAKT study with earlier genetic analysis results available (43), individual PGS for autism, ADHD, anxiety, and depression were communicated as the last part of the session. No clinically significant rare variants were identified in the available exome sequencing and copy number variant data; thus, no rare variants were communicated. All information sessions were delivered by a medical doctor specializing in psychiatry (S.F.F.).

#### Genetic Leaflet (GL) Group

Participants randomized to the GL group received the same study-specific leaflet by email, without in-person contact, including PGS results if available. They were informed that they could contact the study team by phone or email with questions; however, no participant used this option. After completing all study procedures, participants in this group were offered a clinician-led session identical to that provided in the GI group. One participant requested and received this optional session.

### Polygenic score calculation for a subset of participants

DNA collection, extraction, and genotyping procedures are described elsewhere in detail (43). Quality control, phasing, and imputation were completed in a previous study (44).

Four GWAS were used as base data to calculate PGS for autism (13), ADHD (45), anxiety (46) and depression (47). We chose these three additional PGS based on the frequent co-occurrence of these conditions with autism. Only summary statistics of individuals with European ancestry were included, even if some participants also had non-European ancestry. The PGS were calculated using a method described in a previous study (48), in PLINK using the “--score” command (49).

The individual PGS were compared with two reference cohorts representing the general population: the 1000 Genomes Project (50) and a Swedish population-based twin cohort (51), using R version 4.3.2 (52). For each condition, every participant’s PGS was converted into a percentile relative to both reference distributions, and the mean of the two percentiles was calculated. Participants were presented with both the average percentile and the range defined by the two reference percentiles.

### Outcomes

The primary outcome of the study was the change in mGCOS-24 from pre- to post-intervention, measuring empowerment, understanding, and the ability to use genetic information (41).

Secondary outcomes included changes in symptoms of anxiety and depression, assessed using GAD-7 and PHQ-9, respectively.

Beyond the registered analysis, we additionally assessed how many participants had a clinically significant change in the mGCOS-24, defined as an increase of ≥10.3 points in the total score from pre- to post-intervention (53). This analysis was restricted to participants who completed all stages of the study. Total scores were calculated by summing the 24 items on the scale, with four items (Q4, 11, 21, and 22) scored inversely. Participants were categorized into four subgroups based on their intervention arm (GI or GL) and whether they received personalized genetic results (yes or no), and proportions were compared using Fisher’s exact test.

We also conducted exploratory subscale analysis, as we have shown that the mGCOS-24 instrument has psychometric limitations (41). We used the four previously identified subscales with acceptable model fit and psychometric properties: 1) Knowledge (“I know what support is available and how to receive this support”), 2) Hope (“I feel good about my neurodevelopmental condition”), 3) Coping (“I am not distressed about my neurodevelopmental condition”), and 4) Cognitive control (“I understand how my neurodevelopmental condition can affect my family, and how I can help myself and my family”).

### Statistical analyses

Statistical analyses were performed in R version 4.5.1 using the *lme4*, *lmerTest*, and *emmeans* packages (52,54–56). R code was written with the assistance of ChatGPT (OpenAI; GPT-4o mini and GPT-5 mini) and Codon (Karolinska Institutet; based on Claude Opus 5.5, Anthropic) and was reviewed and verified by the authors. Linear mixed-effects models (LMMs) were used to examine changes in outcomes from pre- to post-intervention while accounting for repeated measurements within participants. Participant ID was included as a random intercept, and all models were adjusted for age and sex. Scale sum scores were only calculated for the participants who responded to all items. The LMMs used all available observations, so participants with only a pre-intervention score were retained under a missing-at-random assumption.

The primary analyses compared changes over time between the two active interventions, with subgroups defined by whether participants received their personal genetic information or only general population-level information, using a three-way interaction between Time (pre vs. post), Group (GI vs. GL), and Genetic Results (yes vs. no). Estimated marginal means (EMMs) with 95% confidence intervals (CIs) were calculated from the fitted models. Data cleaning, including the handling of missing values and predefined corrections to participant scores, was performed in R prior to statistical analysis. Changes in subscale scores were analyzed separately for the GI and GL groups. Effect sizes were calculated using Cohen’s d.

## Results

### Recruitment and demographics

In total, 115 autistic individuals completed the baseline questionnaire battery. Of these, 49 declined to participate, and two were excluded after the recruitment target was reached. The final sample consisted of 64 autistic participants, allocated to either the GI group (n = 33) or the GL group (n = 31) (Figure 1B). In the GI group, five participants did not complete the required pre-intervention surveys, and two were unable to schedule a session, resulting in 26 participants who received the intervention, of whom nine received individualized genetic results. One participant did not complete the post-intervention surveys, resulting in 25 participants with complete data. In the GL group, four participants did not complete the pre-intervention surveys and did not receive the leaflet. In total, 27 participants received the intervention, and 12 received individualized genetic results. Two participants did not complete the post-intervention surveys, yielding 25 participants with complete data.

We did not observe significant differences in demographic or clinical characteristics between the intervention arms (Table 1), except for the availability of genetic results and contact with healthcare. The GL group had more participants with individual results available (GI group n = 10, 30.3%; GL group n = 17, 54.8%; p = 0.047). The GI group had more regular contact with psychiatry (GI group n = 24, 72.7%; GL group n = 12, 38.7%; p = 0.006), while the GL group was more likely to not have any healthcare contact (GI group <5; GL group n = 15, 48.4%; p = 0.002). The cohort comprised 33 men (52%) and 31 women (48%), with a mean age of 23 years (range: 16–30) in the GI group and 24 years (range: 19–30) in the GL group. ADHD was the most frequently reported co-occurring condition in both groups (GI group n = 21, 64%; GL group n = 19, 61%), followed by depression and anxiety (Table 1).

**Table 1.** Demographics of study population.

| Demographics | Genetic information session group (GI) (n=33)<br>Number (%) | Genetic leaflet group (GL) (n=31)<br>Number (%) | P-value |
|---|---|---|---|
| Men | 17 (51.5%) | 16 (51.6%) | 0.994 |
| Women | 16 (48.5%) | 15 (48.4%) | 0.994 |
| Age, years (mean, 95% CI) | 22.9 (21.7-24.1) | 23.5 (22.6-24.3) | 0.465 |
| Genetic results available | 10 (30.3%) | 17 (54.8%) | 0.047* |
| Occupation |  |  |  |
| Student | 15 (45.5%) | 11 (35.5%) | 0.417 |
| Employed | 11 (33.3%) | 14 (45.2%) | 0.332 |
| On leave | 0 | <5 | 0.484 |
| Unemployed | <5 | 5 (16.1%) | 0.468 |
| Sick leave compensation | 8 (24.2%) | <5 | 0.123 |
| Long-term sick leave | <5 | <5 | 1 |
| Other occupation | 5 (15.2%) | <5 | 0.198 |
| Regular healthcare contacts |  |  |  |
| General practice | 8 (24.2%) | 8 (25.8%) | 0.885 |
| Psychiatry | 24 (72.7%) | 12 (38.7%) | 0.006* |
| Other healthcare | <5 | 6 (19.4%) | 0.504 |
| No healthcare contact | <5 | 15 (48.4%) | 0.002* |
| Co-occurring conditions |  |  |  |
| ADHD | 21 (63.6%) | 19 (61.3%) | 0.846 |
| Depression | 11 (33.3%) | 9 (29%) | 0.711 |
| Anxiety | 11 (33.3%) | 8 (25.8%) | 0.51 |
| Genetic condition | <5 | <5 | 0.673 |
| Other condition | 10 (30.3%) | 12 (38.7%) | 0.479 |

### Genetic information increased empowerment measured by mGCOS-24

Overall, there was a significant effect of time, with mGCOS-24 scores increasing from pre- to post-intervention across both groups (estimate = 8.22, p < 0.001) (Supplementary Table 2). When examined separately by group, mGCOS-24 scores increased significantly in the GI group (mean difference = 11.34, SE = 2.34, p < 0.001) (Figure 2A). In the GL group, the increase did not reach statistical significance (mean difference = 4.85, p = 0.051). The Time × Group interaction was not statistically significant (estimate = 6.49, 95% CI −0.12 to 13.09, p = 0.060).

**Figure 2.**
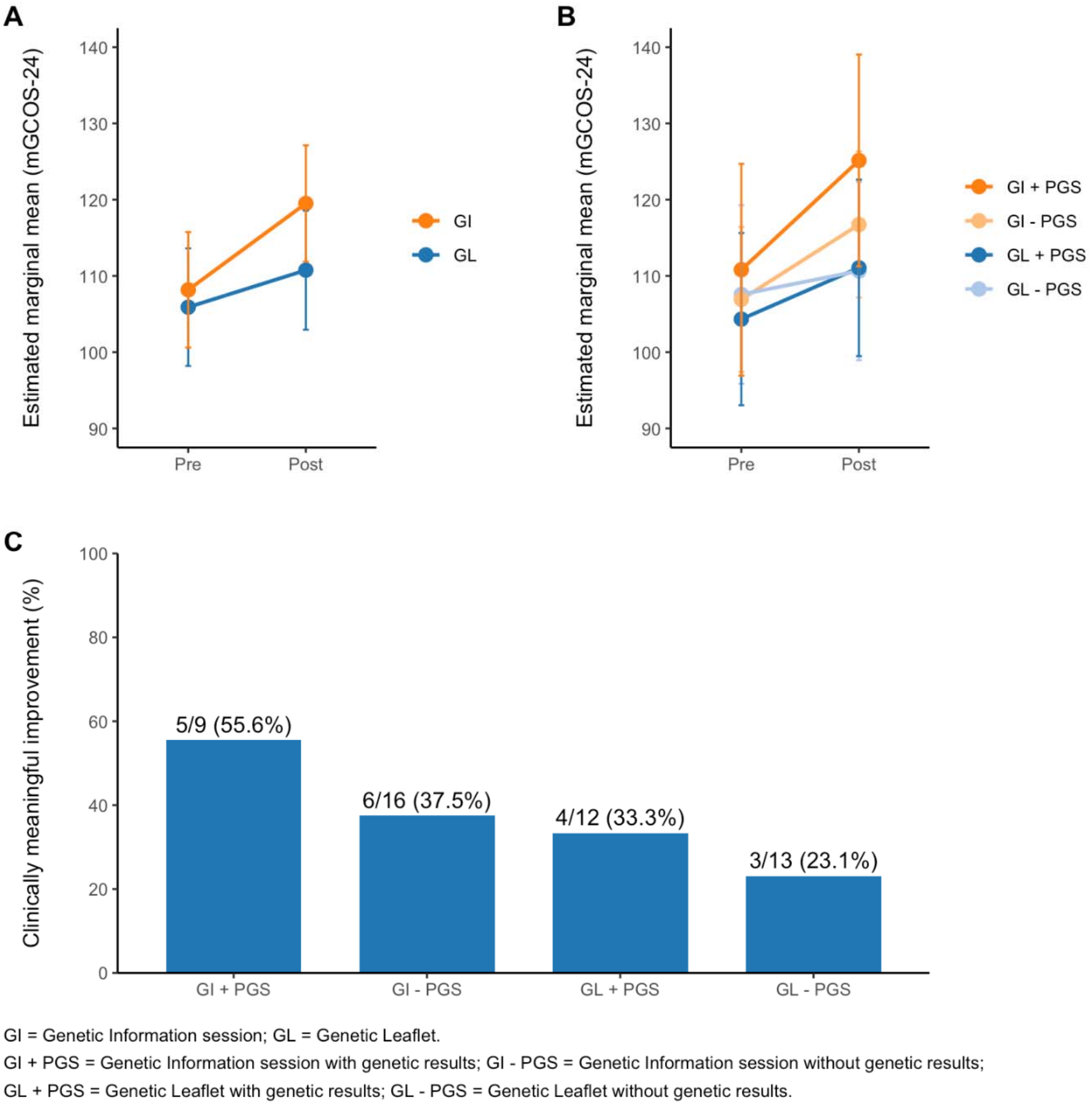
Estimated marginal means and clinically significant improvement in the Modified Genetic Counseling Outcome Scale (mGCOS-24). (A) Comparison between the two intervention groups. Data represent estimated marginal means calculated from the mixed-effects models comparing pre- and post-intervention timepoints. Vertical whiskers represent 95% confidence intervals. (B) Comparison between the two intervention groups with or without receipt of individual PGS. (C) Proportion of participants achieving clinically significant improvement in mGCOS-24 scores, defined as a total score increase of ≥10.3 points between pre- and post-intervention. Percentages are shown for each subgroup.

When stratified by intervention group and the availability of PGS results, mGCOS-24 scores increased significantly in both GI subgroups: GI + PGS (mean increase = 14.33 points, p < 0.001) and GI − PGS (mean increase = 9.82 points, p = 0.001) (Figure 2B). In the GL subgroups, the increase was 6.73 points in GL + PGS (p = 0.061) and 3.08 points in GL − PGS (p = 0.369); neither change reached statistical significance. Neither the Time × Genetic Results interaction (estimate = 3.65, p = 0.459) nor the three-way Time × Group × Genetic Results interaction (estimate = 0.86, p = 0.902) was statistically significant (Supplementary Table 2).

### Clinically significant improvement was most frequent in the GI group with individual genetic results

The proportion of participants achieving a clinically significant improvement of ≥10.3 points on the mGCOS-24 varied across the four subgroups (Figure 2C). The highest proportion was observed in the GI + PGS subgroup (55.6%, 5/9), followed by GI − PGS (37.5%, 6/16), GL + PGS (33.3%, 4/12), and GL − PGS (23.1%, 3/13). However, Fisher’s exact test did not indicate a statistically significant difference between the subgroups (p = 0.489).

### No effects on anxiety and depressive symptoms

For anxiety symptoms, measured by GAD-7, neither the GI group (mean change = −0.71, p = 0.262) nor the GL group (mean change = −0.57, p = 0.382) showed a statistically significant change from pre- to post-intervention (Figure 3A). Similarly, depressive symptoms, measured using the PHQ-9, did not change significantly in either the GI group (mean change = −1.30, p = 0.095) or GL group (mean change = −0.20, p = 0.799) (Figure 3B). The Time × Group interaction was not statistically significant for either GAD-7 (estimate = −0.14, p = 0.879) or PHQ-9 (estimate = −1.10, p = 0.324) (Supplementary Table 3).

**Figure 3.**
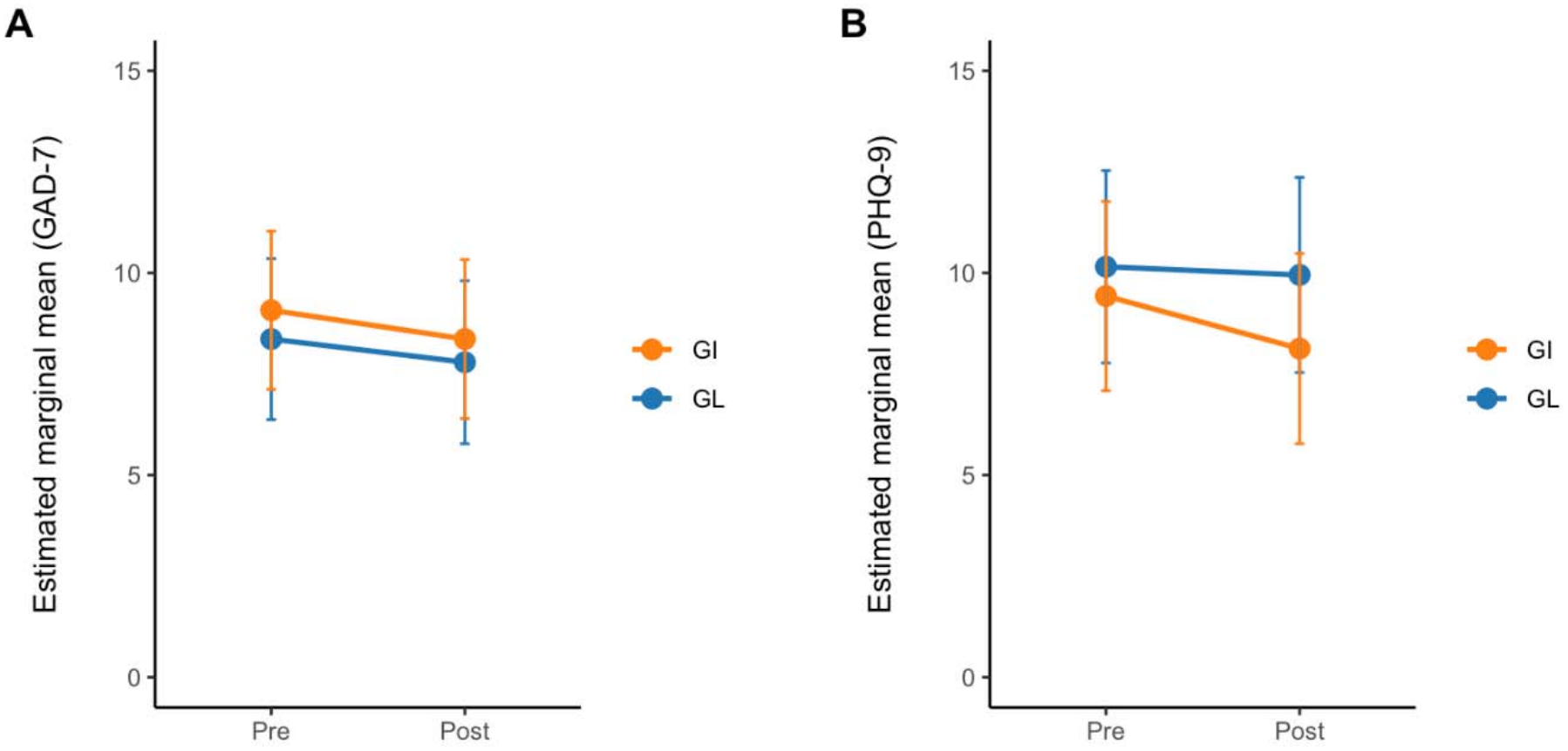
Changes in anxiety and depressive symptoms from pre- to post-intervention. (A) Comparison between the clinician-led genetic information (GI) and genetic leaflet (GL) groups in change in Generalized Anxiety Disorder 7-item scale (GAD-7) scores. (B) Comparison between the GI and GL groups in change in Patient Health Questionnaire-9 (PHQ-9) scores. Data represent estimated marginal means calculated from the mixed-effects models comparing pre- and post-intervention timepoints. Vertical whiskers represent 95% confidence intervals.

### Genetic information primarily improved knowledge and cognitive control

The participants’ responses showed significant improvements in the Knowledge and Cognitive control subscales of mGCOS-24 (41), whereas no significant changes were observed in Hope or Coping (Supplementary Table 4). Both intervention groups showed significant improvements in Knowledge, with a larger effect in the GI group (Cohen’s d = 0.465, p = 0.009) than in the GL group (Cohen’s d = 0.386, p = 0.004). Cognitive control showed a similar pattern, with significant improvements in both the GI group (Cohen’s d = 0.693, p < 0.001) and the GL group (Cohen’s d = 0.431, p = 0.006), with a larger effect in the GI group.

## Discussion

Autism has a strong genetic basis, yet there remains a substantial lack of translation of genetic and genomic findings into initiatives to help support autistic individuals in their everyday lives (57). While research indicates an interest in genetic research among autistic individuals, methods for presenting this information in clinical settings are lacking (23,58). Here, we tested whether receiving genetic information through a clinician-led session or self-guided reading improved autistic participants’ empowerment. Overall, participants showed increased empowerment as measured by the main outcome, mGCOS-24, following the intervention period. However, only the clinician-led GI group showed statistically significant improvements from pre- to post-intervention, whereas improvements in the GL group approached, but did not reach, statistical significance. Furthermore, the magnitude of improvement did not differ significantly between the two groups. This suggests that while a structured, clinician-guided session may yield the most robust benefit, a leaflet providing accessible information about genetic and environmental contributions to autism and related conditions may still be valuable.

To better understand how the intervention worked, we also analyzed the subscales that we recently identified through Rasch psychometric analyses (41). Improvements were seen in the knowledge and cognitive control subscales, but not in the emotional domains of hope and coping. Cognitive control refers to understanding one’s condition and its implications, which can provide a basis for greater control over decisions about one’s health and life (59). Genetic information may therefore first contribute to empowerment by helping individuals to understand how genetic and environmental factors together shape autism. This aligns with recent research indicating that the majority of the autism community considers it important to understand autism’s heritability and desires further education on the topic (60). This interpretation also aligns with previous work in genetic counseling, suggesting that understanding the biological basis of a condition can promote self-knowledge and agency (35,61,62), while other forms of counseling may be more effective to address hope and coping.

We included the return of PGS to compare the effect of general and personal genetic information. In both intervention groups, participants who received their PGS showed larger improvements in empowerment, although these differences were not statistically significant, likely reflecting the small subgroups. Our results suggest that personal genetic results may add value, while genetic information itself appears to be the main driver of empowerment, consistent with previous work showing benefits of genetic counseling even without test results (32,33). It is important to state that there is no current evidence that supports the clinical use of autism PGS (20), and the use of PGS in psychiatry raises ethical concerns such as misinterpretation and reductive interpretations (63). Should PGS for autism or co-occurring conditions gain clinical utility in the future (64), our results suggest they may be best returned by a healthcare provider rather than in written form only.

Although our findings suggest that genetic information may support empowerment among autistic individuals, the extent to which these changes develop over time remains unclear, as we included only a short follow-up as well as no defined control group that did not receive genetic information. Studies of genetic testing suggest that the behavioral and psychological responses to receiving genetic information may evolve over subsequent months (65,66). Future studies should therefore include longer follow-up periods to examine whether early changes in knowledge and cognitive control are maintained and whether they eventually translate into outcomes such as coping, healthcare decision-making, help-seeking, and quality of life.

An additional limitation concerns the primary outcome measure. We have previously shown that the Swedish autism-specific mGCOS-24 has several structural and measurement limitations according to Rasch analysis, and items may be interpreted differently depending on the participants’ ages. Although the subscales we used demonstrated acceptable measurement properties (40), changes in mGCOS-24 total scores should be interpreted with caution. Participants in this study may also differ from the general autistic population; for example, they might have had a greater pre-existing interest in genetics, potentially introducing selection bias. Similarly, participants who did not complete the final assessment were excluded from the post-intervention analyses, and their experiences may have differed from those who completed the study.

Finally, our study only included autistic individuals without intellectual disability, limiting the generalizability of our findings to the broader autistic population. Future research should investigate how genetic information can be made accessible to autistic individuals with diverse intellectual and communication abilities. Moreover, no clinically significant rare genetic variants were identified in participants with available genetic data, limiting the return of individual genetic results to PGS. The impact on empowerment may differ among carriers of pathogenic or likely pathogenic rare variants, for whom genetic counseling could provide a more specific explanation of the underlying biological mechanisms and inform discussions about prognosis and clinical management.

Despite these limitations, our findings provide preliminary support for further investigation of genetic information as a means of supporting autistic individuals. The results suggest that information itself may be valuable, while individualized genetic findings may offer an additional opportunity to make that information personally relevant. This is particularly important given the reported interest in genetic research and individual genetic findings within the autism community in Sweden (23) and among individuals with mental health conditions and their family members (67). At the same time, genetic findings should be communicated in a way that avoids genetic determinism and does not imply that genetic characteristics define an individual’s value, potential, or future (68). Safeguards against stigmatizing or eugenic interpretations are therefore essential, and future interventions should be developed in collaboration with autistic individuals and remain grounded in their priorities (23).

## Conclusion

In this study, we provide preliminary evidence that communicating genetic information may support empowerment among autistic individuals, particularly in knowledge and cognitive control. Clinician-led sessions and the return of individual PGS were both associated with numerically greater improvements, although these differences were not statistically significant, and no short-term effects on anxiety or depressive symptoms were observed. Larger controlled studies with longer follow-up are needed, and future research should investigate accessible, person-centered approaches to communicating genetic information to autistic individuals that translate into meaningful benefits in everyday life.

## Data Availability

All data produced in the present study are available upon reasonable request to the authors.

## Acknowledgments

We thank all the individuals who participated in the study, as without them, this study would not be possible.

## Ethical approval and consent to participate

All participants provided written informed consent prior to participation. All study procedures were performed in accordance with relevant guidelines and regulations, including the principles of the Declaration of Helsinki and its later amendments. This study was approved by the Swedish Ethical Review Authority (Dnr. 2023-06737-01; 2024-04937-02).

## Consent for publication

All participants in the study, as well as the focus group who helped aid in designing the intervention, provided written informed consent.

## Funding

This project received funding from the LifeWatch Foundation for Autism Research, Karolinska Institutet Committee for Research and Strategic Research Area in Neuroscience (StratNeuro) (K.T.). B.C. is supported by a grant from Inserm and the French Ministry of Health (Inserm-AAP Messidore2022-No. 9), as well as by the Canada Leads program and the Dalglish Chair in 22q11.2 Deletion Syndrome at the University Health Network (UHN), Toronto, Canada. The funders had no role in study design, data collection, analysis, interpretation, or writing.

## Conflict of interest

The authors have no conflicts of interest related to the work presented here. K.T. is an associate editor for npj Genomic Medicine within the Nature Publishing Group and serve in the advisory board of CuraAI.

## Generative AI declaration

In preparing this manuscript, the authors used ChatGPT (OpenAI; GPT-4o mini, GPT-5 mini and GPT-6) to assist with writing R code for data processing and visualization (May - June 2025, January 2026 and September - November 2026) and with language refinement, including phrasing, flow and clarity (October - December 2026). Codon (Karolinska Institutet; based on Claude Opus 5.5, Anthropic) was used to assist with R code for figures and with language refinement (November - December 2026). All content, analyses, interpretations and decisions were made by the authors, who reviewed and verified all AI-assisted text and code. The authors take full responsibility for the content of this manuscript.

## Notes

### Competing Interest Statement

The authors have declared no competing interest.

### Clinical Trial

NCT06740760

### Clinical Protocols

https://clinicaltrials.gov/study/NCT06740760

