## Supplementary Material for "Knowledge is Power: Genetic Information and Empowerment Among Autistic Adolescents and Young Adults"

**Fajutrao-Falk et al.**

**Supplementary Table 1. Genetic leaflet contents**

| Section | Core concept explained | Key takeaways | Leaflet page |
| --- | --- | --- | --- |
| Introduction and what is autism | Definition of autism, prevalence and terminology. | Autism is clinically diagnosed (no biological markers available) and frequently co-occurs with other psychiatric/physical conditions | 3 |
| Heritability of autism | Heritability estimates and familial recurrence rates for autism. Environmental factors contributing to autism. | Heritability is 64-91% and siblings to autistics have a significantly higher likelihood of also being autistic. There is no link between vaccines and autism. | 5 |
| Genetic variants and how they are studied | DNA structure, types of genetic variants (common, rare, de novo). | Most variants are inherited but spontaneous de novo mutations also occur. | 5-6 |
| Different genetic conditions and current uses of genetic results | Monogenic vs polygenic conditions and clinical applications | Conditions can be caused by rare single-gene variants, polygenic scores (PGS) or a combination of both. | 6-7 |
| Genetic variation in autism | The proportion of rare vs polygenic risk in autism. | 14-30% involve rare variants; most autistic individuals have a polygenic background with higher average PGS. | 8 |
| The “jar model” and autism | The jar model is a conceptual framework for explaining the interplay between genetic and environmental factors in autism. | Genetic factors are fixed, while environmental factors can vary; reaching the threshold results in autism. | 9-10 |
| Genetic overlaps between autism, ADHD, anxiety and depression | Shared genetic architecture across neurodevelopmental and psychiatric conditions. | Shared phenotypes between autism and other conditions share high genetic overlap. For ADHD (71-79%), depression (65%) and anxiety (49%). | 11 |
| The jar model and mental health | Applying the jar model to mental health vulnerability. | High genetic vulnerability lowers the threshold, meaning mental health challenges can develop earlier or more easily. | 12-13 |
| Finding your own protective factors | Mechanisms of protective factors and personal self-reflection questions | Protective factors act as jar extenders, to both help prevent and also recover from mental illness. Self-reflection questions help identify own individual protective factors. | 13-14 |
| 5 Steps to Mental Wellbeing | Practical, evidence-based lifestyle strategies to promote mental well-being | Focues on connecting with others, continuous learning, physical activity, giving back and staying mindful in the present. | 15 |
| Summary and what this means for you | Synthesised takeaways and psychological impact | Understanding genetics can increase self-compassion, reduce guilt, and guide proactive wellbeing decisions. | 16 |
| How results are calculated and personal PGS results* | GWAS methodology, PGS interpretation and individual percentile results | Current PGS explains only 2-5% of genetic variation and provides experimental percentiles compared to reference groups. | 17-18 |
| Additional material: genetics, inheritance and testing methods | Inheritance patterns (dominant/recessive etc) and genetic test types. | Details how conditions are passed down and compares karyotyping, SNP-microarrays, exome, and whole-genome sequencing. | 20-22 |

*This section was not available to participants without individual results.

**Supplementary Table 2. Fixed effects from the linear mixed-effects model of mGCOS-24**

| Fixed effect | Estimate (SE) | 95% CI | p-value |
| --- | --- | --- | --- |
| All | | | |
| Time (Post vs Pre) | 8.221 (1.725) | 4.840 – 11.601 | <0.001 |
| Age | 0.082 (0.878) | -1.639 – 1.802 | 0.926 |
| Sex (Male vs Female) | -1.992 (5.271) | -12.315 – 8.332 | 0.707 |
| By intervention group | | | |
| Time (Post vs Pre) | 4.850 (2.436) | 0.096 – 9.605 | 0.051 |
| Group (GI vs GL) | 2.269 (5.424) | -8.361 – 12.899 | 0.677 |
| Age | 0.171 (0.882) | -1.557 – 1.900 | 0.847 |
| Sex (Male vs Female) | -1.920 (5.255) | -12.221 – 8.380 | 0.716 |
| Time x Group | 6.485 (3.370) | -0.119 – 13.090 | 0.060 |
| By subgroup | | | |
| Time (Post vs Pre) | 3.077 (3.360) | -3.577 – 9.731 | 0.369 |
| Group (GI vs GL) | -0.657 (7.330) | -15.023 – 13.709 | 0.929 |
| Genetic Results (Yes vs No) | -3.241 (8.416) | -19.737 – 13.254 | 0.702 |
| Age | 0.158 (0.912) | -1.631 – 1.946 | 0.864 |
| Sex (Male vs Female) | -2.752 (6.023) | -14.557 – 9.054 | 0.650 |
| Time x Group | 6.743 (4.451) | -1.981 – 15.458 | 0.136 |
| Time x Genetic Results | 3.650 (4.884) | -5.923 – 13.222 | 0.459 |
| Group x Genetic results | 7.132 (11.335) | -15.084 – 29.348 | 0.537 |
| Time x Group x Genetic Results | 0.867 (6.985) | -12.826 – 14.554 | 0.902 |

**Supplementary Table 3. Fixed effects from the linear mixed-effects model of GAD-7 and PHQ-9 by intervention group**

| Fixed effect | Estimate (SE) | 95% CI | p-value |
| --- | --- | --- | --- |
| GAD-7 | | | |
| Time (Post vs Pre) | -0.575 (0.651) | -1.851 – 0.702 | 0.382 |
| Group (GI vs GL) | 0.713 (1.400) | -2.031 – 3.458 | 0.612 |
| Age | 0.201 (0.227) | -0.244 – 0.646 | 0.380 |
| Sex (Male vs Female) | -2.516 (1.352) | -5.165 – 0.133 | 0.068 |
| Time x Group | 6.485 (3.370) | -0.119 – 13.090 | 0.060 |
| PHQ-9 | | | |
| Time (Post vs Pre) | -0.203 (0.794) | -1.758 – 1.352 | 0.799 |
| Group (GI vs GL) | -0.724 (1.675) | -4.007 – 2.559 | 0.667 |
| Age | 0.462 (0.271) | -0.069 – 0.993 | 0.094 |
| Sex (Male vs Female) | 1.032 (1.614) | -4.194 – 2.131 | 0.525 |
| Time x Group | -1.097 (1.102) | -3.258 – 1.063 | 0.324 |

**Supplementary Table 4. Rasch subscale analysis results**

| **Participants** \| \| \| \| | **Subscale** | **Mean Score Diff** | **P-value** | **Cohen's d** |
| --- | --- | --- | --- | --- |
| All | Whole scale | 8.27 | 1.56*10^-5 | 0.411 |
|  | 1: Knowledge | 0.942 | 1.54*10^-4 | 0.396 |
|  | 2: Hope | -0.192 | 0.539 | -0.0794 |
|  | 3: Coping | 0.327 | 0.0679 | 0.181 |
|  | 4: Cognitive control | 2.23 | 1.75*10^-7 | 0.554 |
| GI-group | Whole scale | 6.38 | 5.987*10^-6 | 0.731 |
|  | 1: Knowledge | 1.04 | 0.00886 | 0.465 |
|  | 2: Hope | 0.308 | 0.465 | 0.117 |
|  | 3: Coping | 0.00 | 1 | 0.00 |
|  | 4: Cognitive control | 2.77 | 1.11*10^-5 | 0.693 |
| GL-group | Whole scale | 3.72 | 0.00975 | 0.417 |
|  | 1: Knowledge | 1.00 | 0.00392 | 0.386 |
|  | 2: Hope | -0.681 | 0.200 | -0.298 |
|  | 3: Coping | 0.273 | 0.329 | 0.129 |
|  | 4: Cognitive control | 1.82 | 0.00649 | 0.431 |

**Supplementary Figure 1. Example presentation of polygenic scores to a study participant**
